# A brain foundation model identifies a bedside cranial haemodynamic signature of atrial fibrillation history after acute ischaemic stroke: an exploratory analysis of RETRAIN Phase 2

**DOI:** 10.64898/2026.12.20.26371061

**Authors:** Anirban Dutta, Sandra Leason, Allam Harfoush, Kausik Chatterjee

## Abstract

**Background:** After acute ischaemic stroke, it remains unclear whether slow cranial haemodynamic fluctuations carry information about cardiac irregularity once the dominant pulse frequency is attenuated. We tested whether a pretrained brain foundation model could identify a signature of atrial fibrillation (AF) history in bedside optical recordings.

**Methods:** In an exploratory cross-sectional analysis, we examined 124 device-off blocks of 48-channel functional near-infrared spectroscopy (fNIRS) from 45 adults with acute ischaemic stroke in RETRAIN Phase 2. Ten had a documented history of AF. Rhythm during recording was not adjudicated. We applied a 0.7 Hz low-pass filter before encoding with the frozen Universal Brain Model. We evaluated discrimination by leave-one-participant-out classification and arm-stratified permutation. We compared held-out scores with optical spectra, cardiac modal damping estimated before low-pass filtering and electrocardiographic RR variability.

**Results:** The area under the receiver operating characteristic curve was 0.81 (95% conditional bootstrap interval 0.66–0.93, p = 0.006). Conventional features yielded 0.76 (paired difference 0.05, 95% bootstrap interval −0.07 to 0.17). A larger encoder yielded 0.81. In a post hoc analysis, the baseline classifier yielded 0.79 during device use in the same cohort. Five permutations of the encoder weights yielded 0.55–0.64. After adjustment for AF history, higher scores correlated with lower relative very-low-frequency power (partial ρ = −0.70), higher relative respiratory-band power (0.60), greater cardiac modal damping (0.48) and greater RR variability (0.38).

**Conclusions:** Slow cranial haemodynamic fluctuations distinguished participants with a documented history of AF after stroke. The association with RR variability warrants testing whether the score tracks electrocardiographically confirmed changes in rhythm within individual patients.

**Trial registration:** ClinicalTrials.gov NCT07197996.

## 1. Introduction

Continuous electrocardiography can identify an irregular rhythm at the bedside. A separate question for stroke and intensive care teams is whether that irregularity accompanies changes in haemodynamics at the head. Atrial fibrillation (AF) provides a clinical setting in which to investigate this relationship. A history of AF, AF first detected after stroke and AF present during monitoring answer different clinical questions. Extended monitoring can reveal previously unrecognised AF [1]. Atrial disease may predispose to stroke even when the rhythm is regular [2]. Conversely, acute brain injury can disturb autonomic control and precipitate arrhythmia, myocardial injury or ventricular dysfunction as part of stroke–heart syndrome [3]. This syndrome has also been linked to longer-term cognitive outcomes [4]. In severe sepsis, new-onset AF is associated with in-hospital stroke and death [5]. For bedside monitoring, the challenge is to distinguish the haemodynamic consequences of the current rhythm from those of pre-existing disease.

During AF, cerebral perfusion may fall [6,7] and irregular ventricular cycle lengths can alter cardiac output [8]. Simulations predict transient distal hypoperfusion and pressure excursions even when average flow changes little [9–11]. In patients undergoing cardioversion, forehead near-infrared spectroscopy showed less beat-to-beat variability in a perfusion index after restoration of sinus rhythm [12]. Cerebrovascular reactivity, autoregulation and neurovascular coupling may also differ in people with AF [13,14]. These observations are relevant to cognitive risk [15] and to acute stroke, where autoregulation itself can be impaired [16,17].

Interactions between physiological oscillations have long been studied in cardiovascular physiology and critical illness [18,19]. Functional near-infrared spectroscopy (fNIRS) records a mixture of scalp and cerebral haemodynamics, including fluctuations related to blood pressure, respiration and cardiac pulsation [20,21]. Despite uncertain anatomical origin, slower fluctuations can be examined for associations with AF history after attenuation of the cardiac fundamental.

The Universal Brain Model (UBM) uses a transformer pretrained on approximately 113,000 hours of recordings across five modalities, including fNIRS, through masked signal reconstruction and stimulus prediction [22]. A frozen encoder provides fixed features for a small cohort. Its ability to distinguish participants does not establish that it predicts how physiology evolves. Joint-embedding predictive architectures [23] and work on physiological waveforms in intensive care [24,25] motivate a separate test of temporal prediction.

We analysed device-off recordings from RETRAIN Phase 2 [26]. Earlier work examined oxygenation during lower-limb stimulation after stroke [27]. Here we compared UBM with conventional spectral features and encoders with permuted weights. We then related each held-out score to simultaneously recorded electrocardiographic (ECG) variability and to optical oscillations estimated by combining the natural excitation technique with dynamic mode decomposition (NExT-DMD) [28–30]. Figure 1 summarises the analysis. Our primary question was whether slow optical fluctuations distinguished participants with documented AF history. We also asked whether the score correlated with RR variability after accounting for AF history and whether discrimination persisted during device use.

**Fig. 1.**
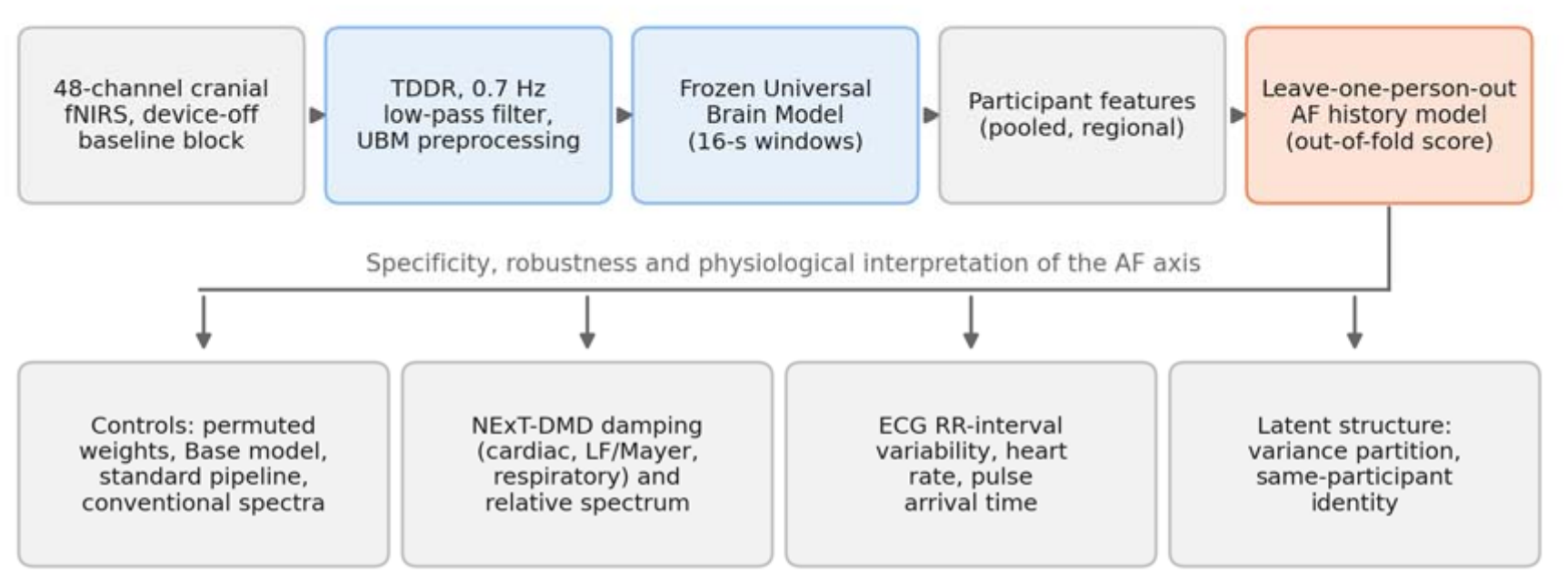
From optical recordings to participant scores. Temporal derivative distribution repair (TDDR) and additional low-pass filtering preceded Universal Brain Model (UBM) encoding. The 0.7 Hz low-pass filter attenuated the cardiac fundamental. The classifier used one vector per participant. The lower branches show comparisons and analyses of the held-out score for atrial fibrillation (AF) history.

## 2. Methods

### 2.1. Trial, participants and ethics

RETRAIN Phase 2 was a single-centre, open-label randomised mechanistic trial at the Countess of Chester Hospital NHS Foundation Trust, UK [26]. Adults admitted to the stroke unit with confirmed acute ischaemic stroke who required venous thromboembolism prophylaxis were eligible. Protocol ISS-BBF-002 v3.1 (8 September 2025) extended eligibility from 36 to 72 h after onset. Exclusions included contraindications to either device, inability to complete the approved consent or consultee process, conditions precluding fNIRS and neurological disorders likely to confound monitoring.

Computer-generated sequences allocated participants 1:1 within baseline National Institutes of Health Stroke Scale (NIHSS) strata of 0–6, 7–15 and >15. Participants received bilateral common peroneal nerve neuromuscular electrical stimulation (CPN-NMES, geko T3, Firstkind Ltd) or sequential intermittent pneumatic compression (IPC) [31,32]. The devices were visible to participants and clinicians. Primary trial fNIRS extraction was blinded to allocation. Participants sat for up to two sessions daily over two consecutive days. Each session included approximately 5 min with the device off followed by 5 min with it on. Hardware triggers marked block boundaries. The companion trial report (Chatterjee et al., manuscript under review) addresses intervention-related haemoglobin changes and lesion location. This exploratory observational analysis concerns recorded AF history during the same admission. Only device allocation was randomised. We included all participants with eligible paired recordings. The parent trial determined the available sample size. The UK Health Research Authority reviewed the trial (IRAS 355812). The North East – Newcastle and North Tyneside 1 Research Ethics Committee issued a favourable opinion on 19 May 2025 (25/NE/0090). Participants with capacity gave written informed consent. When capacity was impaired, the team obtained consultee advice under the approved protocol. The trial followed ISO 14155:2020, ICH E6(R2) and the Declaration of Helsinki.

### 2.2. Clinical information

The secondary dataset contained trial arm and histories of AF and congestive cardiac failure (CCF). We classified a “yes” entry in the clinical AF history field as positive. The comparison group comprised participants without a recorded positive history. We did not adjudicate rhythm during recording. The comparison group could therefore include people with unrecognised AF. Only one participant had CCF. Aggregate clinical characteristics were available from the parent report, but age, sex, stroke severity, imaging, reperfusion treatment and medication were unavailable for individual adjustment in this analysis.

### 2.3. Recordings

Trained staff positioned a NIRSport2 cap (NIRx Medical Technologies) using the international 10–20/10–5 system. Sixteen sources and 16 detectors formed 24 channels per hemisphere across frontal, central, temporal and adjacent regions. The montage lacked short-separation channels because reliable coupling through hair was difficult to maintain. Two-wavelength optical data were sampled at 5.09 Hz (4.36 Hz in 13 recordings). ECG, thoracic respiration, finger photoplethysmography (PPG) and peripheral oxygen saturation were recorded at 500 Hz on the same clock. We selected files with at least one stimulus marker and a rounded duration of at least 330 s. Eligible sessions required identifiable device-off and device-on blocks with at least one complete encoder window in each. For sessions with multiple files, we preferred the file with the smallest combined timing error across both boundaries. Each trigger had to fall within 3 s of its boundary. If no file matched both, we used the closest start match within 3 s, then the closest end match within 3 s if necessary. We used the sole file for single-file sessions. Classifier training used only device-off windows.

### 2.4. Attenuation of cardiac pulsation before encoding

We converted intensity to optical density, applied temporal derivative distribution repair (TDDR) [33] and filtered each channel forwards and backwards with an eighth-order Butterworth low-pass filter at 0.7 Hz. We reconstructed intensity for the UBM processor and disabled repeat TDDR. The fNIRS pipeline used MNE-Python [34], modified Beer–Lambert conversion (partial pathlength factor 0.1), nominal 0.01–0.5 Hz filtering, resampling to 5 Hz, robust scaling by recording and clipping at ±5. The standard comparator passed the original file to the released processor with its default motion settings. This comparison evaluates the complete preprocessing routes. Attenuation above 0.7 Hz does not exclude slower modulation of pulse amplitude or overlap at the filter transition.

### 2.5. Foundation-model encoding

We used frozen UBM v0.1 Tiny (5.3 million parameters, 192 features per token) and Base (85 million, 768 features) [22]. Each 16-s window advanced by 4 s. Each token represented 2 s from one source–detector pair with its Montreal Neurological Institute (MNI) coordinates. We averaged tokens across time and channels for the pooled representation. For regional Tiny features, we split pairs by hemisphere and median anterior–posterior position and concatenated the four quadrant means (768 features). We averaged windows wholly within each device-off block and then averaged blocks with equal weight per participant. Pooled Tiny was the main analysis. Base tested sensitivity to model size in the same cohort.

### 2.6. Discrimination of AF history

Each of 45 folds held out one participant and all their sessions. We standardised features and fitted principal component analysis on the other 44 participants, retained five components and fitted a ridge classifier (penalty 1). We applied these transformations and the fitted classifier to the held-out participant. Higher scores indicated greater similarity to the AF-history group. Each participant contributed one prediction to the main analysis regardless of session count. Scores were not calibrated probabilities. We calculated the area under the receiver operating characteristic curve (AUROC) across held-out scores. We resampled participants within AF groups 4,000 times with scores fixed. These intervals describe variation conditional on the fitted predictions and omit model refitting uncertainty. For the main tests we permuted AF labels within trial arm, preserving arm-specific counts. We used 2,000 permutations for pooled and regional Tiny and 500 for secondary comparisons in Table 2. Each permutation repeated the fitting procedure. The upper-tail p value was the number of permuted AUROCs at least as large as the observed value plus one, divided by the number of permutations plus one.

### 2.7. Control and robustness analyses

We permuted entries separately in each Tiny parameter tensor for five seeds and varied encoder size, preprocessing, component count (2, 3, 5, 10 or 20) and ridge penalty (0.1– 100). The conventional analysis applied the 0.7 Hz filter after haemoglobin conversion. Welch spectra used 100-s segments with 50% overlap. For oxyhaemoglobin (HbO) and deoxyhaemoglobin (HbR) we integrated power over very low frequencies (VLF, 0.01–0.04 Hz), low frequencies (LF, 0.04–0.15 Hz), the respiratory range (0.15–0.40 Hz) and 0.40–0.70 Hz. Relative power used each channel’s 0.01–0.70 Hz total. Quadrant medians yielded 32 log absolute and 32 relative powers. Eight LF correlation features summarised HbO channel pairs and within-channel HbO–HbR correlations by quadrant. We combined these 72 features and evaluated a separate 20-bin logarithmic HbO spectrum. We averaged session features per participant and compared held-out AUROCs by 5,000 paired, AF-stratified bootstrap resamples. We also appended mean good-channel count, median heart rate and median pulse arrival time before dimension reduction. For the three variables alone we used three components. Where needed, the auxiliary and modal classifiers replaced missing features with medians from the training participants of each fold.

### 2.8. Modal and spectral interpretation

NExT-DMD estimates modes from lagged cross-correlations [28,30,35]. We required at least four channels with a scalp coupling index ≥0.75 [36] and source–detector distance ≥20 mm. Cardiac analysis used motion-corrected HbO before the 0.7 Hz low-pass step. A third-order Butterworth band-pass filter was applied forwards and backwards from 0.6 Hz to min(3.5 Hz, 0.45 × sampling rate). The pole search began at 0.7 Hz and ended below min(2.6 Hz, 0.45 × sampling rate). Both upper bounds were therefore approximately 1.96 Hz (118 beats/min) at 4.36 Hz sampling and 2.29 Hz (137 beats/min) at 5.09 Hz sampling. We standardised channels in trailing 20-s windows, retained up to four principal components and used a 5-s correlation lag, 1.2-s delay embedding and rank 12. For each continuous-time pole λ we calculated frequency |Im λ|/(2π) and damping ratio ζ = −Re λ/|λ|. Among eligible poles (−0.05 < ζ < 0.9) we selected the largest product of fitted amplitude magnitude and mode norm.

For LF modes we filtered HbO at 0.02–0.30 Hz, interpolated to 4 Hz and used up to three components, a 40-s lag, 15-s embedding and rank 10. We selected modes in the Mayer range (0.06–0.15 Hz [37]) and 0.02–0.15 Hz. Respiratory analysis used 0.10–0.60 Hz, a 15-s lag, 5-s embedding and rank 10. We selected the dominant eligible pole within 0.03 Hz of the block respiratory belt frequency. We detected ECG peaks after 5–30 Hz filtering, enforcing a 0.30-s minimum separation and retaining peaks preceded by intervals between 0.25 and 2.5 s. In trailing 16-s windows with at least nine peaks, RR coefficient of variation (RR CV) was the standard deviation divided by the mean RR interval. We took medians across eligible windows and then sessions for physiological features. For relative HbO power, we averaged session values and then the four quadrant summaries. We compared 60 times the cardiac pole frequency in Hz with ECG heart rate at the same window end. We summarised absolute differences and the proportion within 6 beats/min. We also checked how often ECG rate exceeded the pole search limit. These overlapping windows describe agreement and do not constitute independent patients.

### 2.9. Session identity and temporal prediction

We partitioned standardised device-off window variance across participants, sessions within participants and windows within blocks. To describe dependence at a 16-s lag we divided half the sum of squared differences between windows four strides apart by the corresponding sum of squared deviations from the block mean. We also estimated median within-block autocorrelations across device-off and device-on periods. For session identification, we standardised session means, normalised the rows of the first ten left singular vectors and selected the most similar other session by cosine similarity. Chance was the average fraction of eligible alternatives belonging to the same participant.

For a separate prediction analysis we retained low-pass filtering but disabled the UBM high-pass step. In five participant-grouped folds, ridge regression (penalty 10) predicted eight training-derived embedding components at gaps of 0, 4, 8 and 16 s. Predictors comprised the current and preceding non-overlapping embedding windows, with or without heart rate, RR CV, PPG amplitude, pulse arrival time and respiratory rate. Gain was the proportional reduction in mean squared error after adding systemic variables. We compared aligned histories with histories shifted by 60 s and compared aligned gain between periods. We used 10,000 participant bootstrap samples and 20,000 sign flips. We assessed device-associated shifts in a five-component subspace using participant-level sign flips. As a time control we compared shifts across activation with shifts between the first and last 100 s of baseline using a paired Wilcoxon test. Additional comparisons used non-overlapping thirds. Device activation always followed baseline. In a post hoc analysis, we applied the model fitted to the other participants’ device-off data to both periods of each held-out participant. We scored the first and last 100 s of baseline and the first 100 s after activation. We repeated the analysis with 60-s segments. Each segment required at least three complete encoder windows. We defined activation change as first on minus last off and baseline drift as last off minus first off. We averaged changes across sessions for each participant and tested mean changes with 20,000 sign flips. To test whether score changes differed by AF history across the two arms combined, we refitted the classifier for each of 2,000 label permutations within trial arm. Table S1 presents arm-specific subgroup means descriptively.

### 2.10. Statistical analysis

The participant was the unit for AF discrimination and correlations. We calculated Spearman correlations and correlated the residuals of ordinal ranks regressed on AF history. For partial correlations we used a two-sided t approximation with n − 3 degrees of freedom. We did not adjust for multiple comparisons. The nominal p values are exploratory because training folds overlap, some variables share the optical signal and multiple associations were examined. We used Python 3.12, PyTorch 2.11, universal-brain 0.1.1 and MNE-Python 1.13.

We also correlated participant-level changes in score with changes in physiological measures. Cardiac-band HbO amplitude was the median across channels of the mean absolute deviation from each channel’s 16-s mean. The companion pulsatility study used a different measure, the standard deviation of the across-channel median of cardiac-band total haemoglobin (Dutta et al., manuscript under review). We assessed LF, Mayer and belt-referenced respiratory modes only over whole blocks. We used paired Wilcoxon tests to compare physiological changes at activation with drift or whole-block changes with zero. We compared changes by AF history using Mann–Whitney tests. Each test used participants with the required observations. Supplementary Tables S1–S3 report these post hoc analyses.

### 2.11. Exploratory comparison with electrocardiography

In a secondary analysis, we compared AF-history discrimination across modalities in the 44 participants with ECG recordings, using device-off data aggregated by participant. The 45-participant analysis remained the primary result. A frozen single-lead ECG foundation model, ECGFounder [38], processed consecutive 10-s ECG windows sampled at 500 Hz. We applied the developers’ preprocessing of 50 Hz notch filtering, 0.67–40 Hz band-pass filtering, median-filter baseline removal and standardisation of each window. We averaged the final 1,024 features over time within each window. We then averaged these features and the predicted AF probability across windows for each participant. RR features were heart rate, RR CV and the root mean square of successive RR differences divided by the mean RR interval, averaged across eligible 10-s windows. Heart rate required at least four R peaks and both variability measures required at least seven RR intervals. We refitted pooled Tiny, conventional optical, ECGFounder and RR classifiers with the leave-one-participant-out procedure in Section 2.6. We fitted imputation, standardisation, principal component analysis and ridge classification within training folds. Single-modality models retained five components per optical or ECGFounder feature set and three for the RR model. Combined models used five components per encoder and retained the three standardised RR features directly when included. The ECGFounder AF probability required no fitting. The initial multimodal models combined ECGFounder components with RR features, with and without five UBM components, and combined RR features with UBM components. A post hoc model combined ECGFounder and UBM components. We compared AUROCs by 4,000 paired, AF-stratified bootstrap resamples. We related held-out UBM scores from the primary analysis to the mean ECGFounder AF probability by partial Spearman correlation adjusted for AF history and then also for RR CV and heart rate. We repeated the AF probability comparison and partial correlations after inverting ECG polarity. We termed windows with a predicted AF probability above 0.5 AF-like. These model outputs are not adjudicated rhythm labels.

## 3. Results

### 3.1. Participants and recordings

Of 320 patients screened, 258 were ineligible and nine declined. The parent trial randomised 53 participants and included 49 in its primary fNIRS analysis (Table 1). The separate recording inventory contained 200 files from 50 participants, of which 172 files met encoding criteria. Matching yielded 124 sessions from 45 participants. Ten had documented AF history (22%), seven in the CPN-NMES arm and three in the IPC arm (Fisher exact p = 0.47). In the parent trial, eight CPN-NMES and three IPC participants received thrombolysis. Two and five, respectively, underwent mechanical thrombectomy. Device-off blocks lasted a median of 308 s (range 272–370) and contributed a median of 73 windows (minimum 64).

**Table 1.** Parent trial and secondary AF analysis populations.

| **Measure** | **CPN-NMES** | **IPC** | **Total** |
|---|---|---|---|
| **Parent trial, randomised** | **27** | **26** | **53** |
| Age, years, mean (SD) | 73.2 (14.0) | 72.5 (12.6) | – |
| Male, n | 19 | 21 | 40 |
| NIHSS, median (IQR) | 3 (2–10) | 4.5 (2–8) | – |
| Days to monitoring, median (IQR) | 2 (1–2.8) | 2 (2–3) | – |
| AF history in parent trial, n | 7 | 3 | 10 |
| Primary trial fNIRS analysis, n | 26 | 23 | 49 |
| **Secondary AF analysis, n** | **25** | **20** | **45** |
| History of AF, n (%) | 7 (28) | 3 (15) | 10 (22) |
| History of CCF, n | 1 | 0 | 1 |
| Device-off blocks, n | – | – | 124 |
| Device-off block duration, s, median (range) | – | – | 308 (272–370) |
| Encoder windows per block, median (minimum) | – | – | 73 (64) |
| fNIRS source–detector pairs | – | – | 48 |

Parent characteristics refer to all 53 randomised participants (Chatterjee et al., manuscript under review). The primary fNIRS and AF analyses used different selection criteria. NIHSS, National Institutes of Health Stroke Scale. IQR, interquartile range. AF, atrial fibrillation. CCF, congestive cardiac failure. Dashes indicate pooled summaries only.

### 3.2. Discrimination of documented AF history

Pooled Tiny yielded an AUROC of 0.81 (95% interval 0.66–0.93, permutation p = 0.006) and regional Tiny yielded 0.82 (0.66–0.95, p = 0.004) (Table 2, Fig. 2). Combined conventional features yielded 0.76. The paired AUROC difference between pooled Tiny and conventional features was 0.05 (95% bootstrap interval −0.07 to 0.17). Quadrant AUROCs ranged from 0.73 to 0.84. Adding channel count, heart rate and pulse arrival time yielded 0.81 for pooled and 0.82 for regional features. The three variables alone yielded 0.58. In a post hoc transfer analysis, the classifier trained on device-off data yielded an AUROC of 0.79 on device-on blocks from the held-out participants.

**Table 2.** Participant-level discrimination of AF history (10 with and 35 without documented AF).

| **Representation** | **Features** | **AUROC (95% CI)** | **p** |
|---|---|---|---|
| UBM Tiny, low-pass, pooled | 192 | 0.81 (0.66–0.93) | 0.006 |
| UBM Tiny, low-pass, regional | 768 | 0.82 (0.66–0.95) | 0.004 |
| UBM Tiny, pooled, with covariates | 195 | 0.81 | 0.004 |
| UBM Tiny, regional, with covariates | 771 | 0.82 | 0.006 |
| UBM Base, low-pass, pooled | 768 | 0.81 (0.65–0.93) | 0.002 |
| UBM Base, standard, pooled | 768 | 0.75 (0.58–0.89) | 0.022 |
| UBM Tiny, standard, pooled | 192 | 0.72 (0.53–0.88) | 0.032 |
| Conventional power and correlations | 72 | 0.76 (0.60–0.89) | 0.012 |
| Conventional relative spectrum | 20 | 0.74 (0.55–0.91) | 0.020 |
| UBM Tiny with permuted weights, pooled, five seeds | 192 | 0.55–0.64 | 0.16–0.37 |

AUROC, area under the receiver operating characteristic curve. UBM, Universal Brain Model. Intervals use fixed held-out scores. Covariates were good-channel count, heart rate and pulse arrival time. The standard pipeline used the original recordings. The last row gives ranges across five seeds. The combined conventional model included spectral and correlation features.

**Fig. 2.**
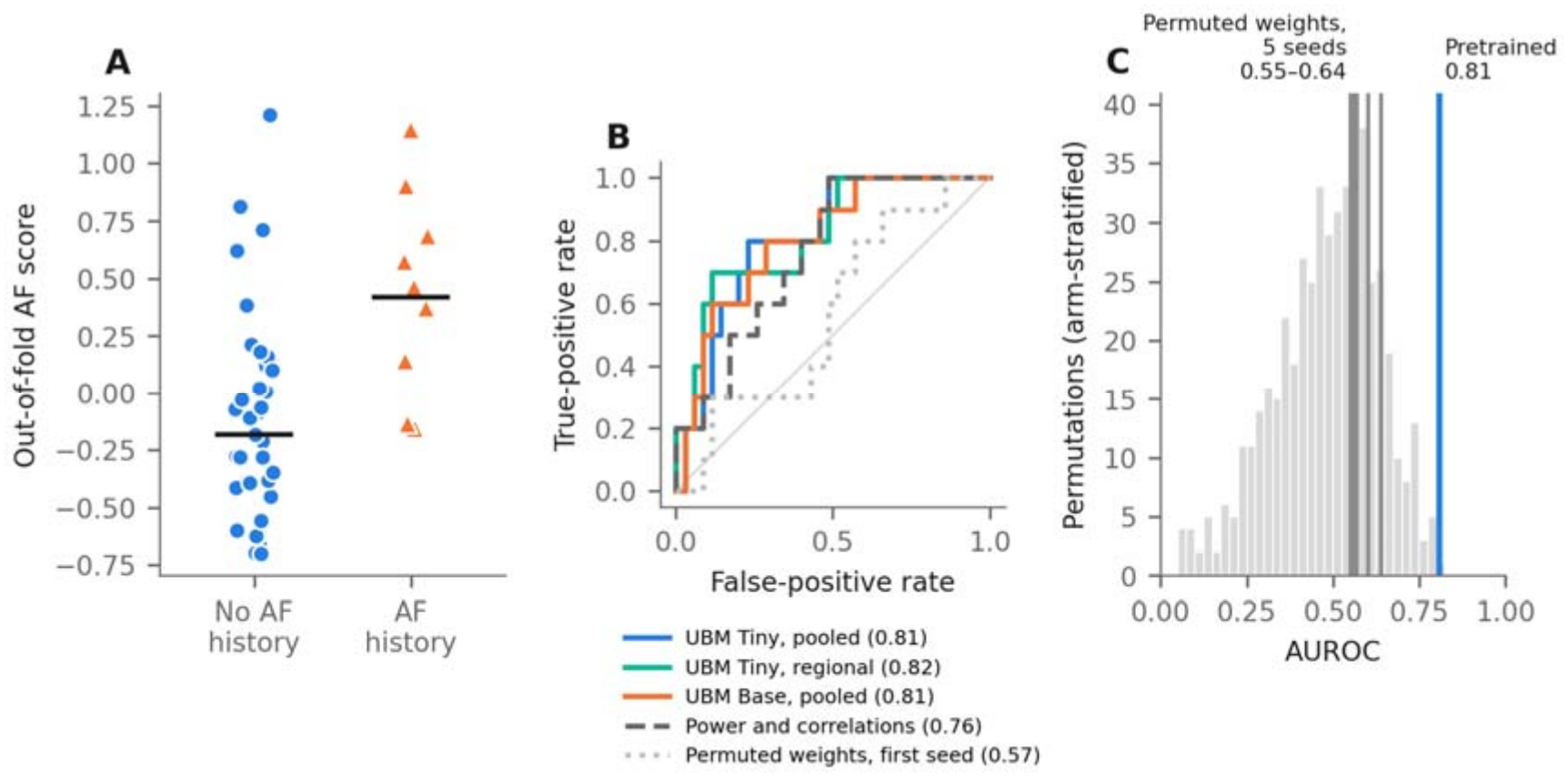
Discrimination of atrial fibrillation (AF) history. (A) Held-out pooled Tiny scores and medians for 35 participants without a recorded history of AF and 10 with a recorded history. (B) Receiver operating characteristic curves with areas in parentheses. The conventional comparator includes 64 power and eight correlation features. (C) Grey bars show 500 arm-stratified label permutations for the illustration. Vertical lines mark five weight permutations and the pretrained model. The main pooled test used 2,000 label permutations.

### 3.3. Sensitivity to weights, preprocessing and feature choice

With permuted Tiny weights, AUROCs ranged from 0.55 to 0.64 (mean 0.58). Base yielded 0.81. With standard preprocessing, Tiny and Base yielded 0.72 and 0.75, respectively. Across three, five or ten components and penalties of 0.1–100, Tiny yielded 0.80–0.82. Absolute power, relative power and the relative spectrum yielded 0.76, 0.73 and 0.74, respectively. Conventional scores correlated with the UBM score (r = 0.50–0.65).

### 3.4. Physiological correlates of held-out scores

Of 9,138 device-off windows, 7,931 had valid ECG estimates and 7,788 had both ECG and optical estimates. In these paired windows, the median absolute difference between cardiac pole frequency and ECG heart rate was 0.8 beats/min. The estimates were within 6 beats/min in 72% of windows. ECG heart rate exceeded the sampling-dependent upper limit in 273 of 7,931 windows with valid ECG estimates (3.4%). All paired estimates came from recordings sampled at 5.09 Hz. No device-off ECG estimates were available at 4.36 Hz. After adjustment for AF history, higher scores correlated with lower relative HbO power in the VLF band (partial ρ = −0.70) and higher relative power at 0.15–0.40 Hz (0.60) and 0.40–0.70 Hz (0.51, all p < 0.001) (Fig. 3). Scores also correlated with estimated cardiac damping (0.48, p = 0.001), RR CV (0.38, p = 0.011) and heart rate (0.31, p = 0.041). Among the 35 participants without recorded AF, corresponding unadjusted correlations for VLF power, cardiac damping and RR CV were −0.68, 0.48 and 0.33.

**Fig. 3.**
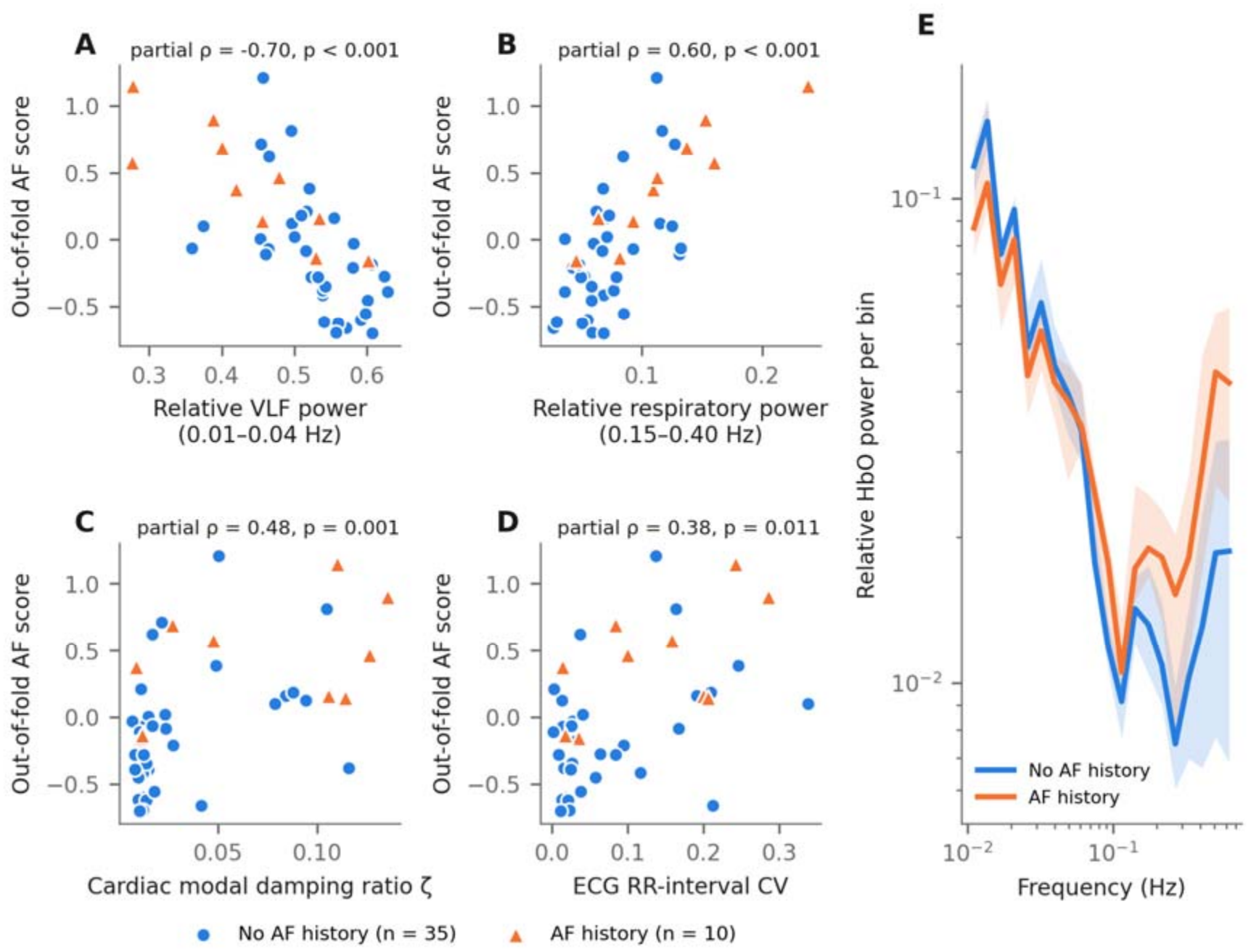
Optical and electrocardiographic correlates of the pooled Tiny score. Panels A–D show unadjusted observations for relative very-low-frequency power, relative respiratory-band power, estimated cardiac damping and RR coefficient of variation. Annotations give partial rank correlations controlling for atrial fibrillation (AF) history and nominal p values. (E) Median relative oxyhaemoglobin (HbO) power and interquartile ranges across 20 logarithmic bins. Orange indicates a recorded history of AF and blue indicates no recorded history.

### 3.5. Session identity and temporal variation

The nearest session belonged to the same participant for 33% of 118 eligible queries with Tiny and 36% with Base (estimated chance level 1.8%). With permuted Tiny weights the range was 10–15%. Between-participant differences accounted for 31.8% of variance, between-session differences for 22.6% and within-block variation for 45.6% (Fig. 4). The component associated with dependence at a 16-s lag accounted for 8.6% of total variance (Fig. 4A). Across both periods, median embedding autocorrelation at 16 and 24 s was 0.21 and 0.02, respectively, compared with 0.78 and 0.64 for window-averaged HbO.

**Fig. 4.**
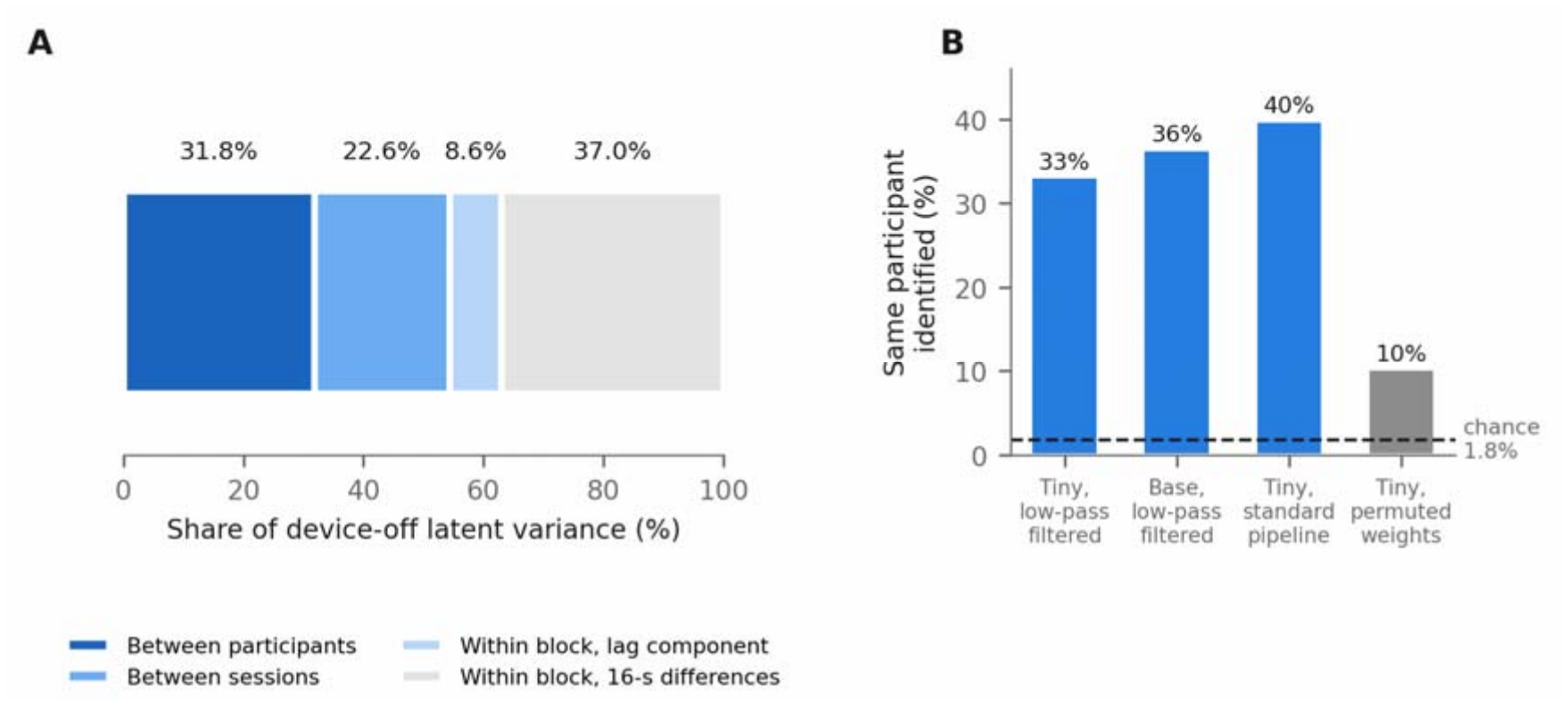
Variation across participants and sessions. (A) Rounded variance components for device-off Tiny embeddings. The grey segment represents normalised half-squared differences at 16 s scaled by within-block variance. Its complement within the block is the lag component. This statistic describes dependence at one lag. It does not quantify forecasting accuracy. (B) Same-participant matches among 118 session queries. The dashed line marks the estimated chance rate. The grey bar shows the first permuted seed (range 10–15% across five seeds).

### 3.6. Exploratory comparison with electrocardiography

Forty-four participants, including ten with AF history, had ECG recordings. In this matched cohort, pooled Tiny refitted within the 44 participants yielded an AUROC of 0.83 (Supplementary Table S4). Conventional optical features yielded 0.78, ECGFounder features 0.74, the ECGFounder AF probability 0.72 and RR features 0.56. The AUROC difference between pooled Tiny and RR features was 0.26 (95% conditional bootstrap interval 0.06–0.47). The differences from conventional optical features (0.05, −0.05 to 0.17), ECGFounder features (0.09, −0.09 to 0.30) and the ECGFounder AF probability (0.11, −0.07 to 0.31) had intervals that included zero. Adding UBM components increased the AUROC of the combined ECGFounder and RR model from 0.58 to 0.79 (0.21, −0.003 to 0.45) and that of RR features from 0.56 to 0.78 (0.21, −0.0001 to 0.43). In a post hoc model, adding UBM components to ECGFounder features increased the AUROC from 0.74 to 0.81 (0.07, −0.08 to 0.26). After adjustment for AF history, held-out UBM scores correlated with the mean ECGFounder AF probability (partial ρ = 0.42, p = 0.005). The partial correlation fell to 0.14 (p = 0.38) after further adjustment for RR CV and heart rate.

## 4. Discussion

### 4.1. Principal findings

A pretrained encoder identified a signature of AF history in bedside cranial recordings after acute stroke. Higher scores were associated with greater cardiac modal damping and RR variability. Both associations were also positive in participants without recorded AF. This finding makes beat irregularity a plausible contributor and suggests that the score may not be specific to AF. The larger model gave similar discrimination in the same participants. All five weight permutations reduced discrimination, suggesting that the learned weights contributed to the result.

Conventional features captured much of the same variation. The interval for the paired AUROC difference was compatible with either better or worse discrimination by the encoder. Future studies should test whether the model adds information beyond an inexpensive spectral analysis.

### 4.2. Potential physiological mechanisms linking AF history to slow optical fluctuations

Irregular ventricular filling can change stroke volume [8]. Models predict that pressure and flow fluctuations propagate into distal vessels [9,10], and cardioversion studies support a rhythm-dependent change in optical variability [12]. If this pathway contributes to our findings, a change of rhythm within an individual should coincide with a change in the optical score at comparable mean heart rate. The present between-participant correlations cannot test that prediction. RR variability also reflects ectopy, respiratory modulation and detection errors.

Adjustment for RR variability and heart rate attenuated the association between optical scores and ECGFounder output. Both models may capture aspects of cardiac timing. This analysis cannot establish mediation. ECGFounder classified most device-off windows as AF-like in 6 of 10 participants with AF history and 8 of 34 without. Without adjudicated ECG, we cannot distinguish unrecognised AF from model misclassification. In the 30 participants with AF-like classifications in at most half of their windows, the held-out UBM AUROC was 0.80.

Only four of these participants had AF history, so this estimate is highly uncertain. The initial combination of ECGFounder and RR features yielded 0.58, lower than ECGFounder features alone (0.74). This pattern is compatible with overfitting given ten participants with AF history. The matched comparison does not show that optical recordings outperform ECG or add independent information.

Interpretation of the spectrum requires particular care. Relative powers share a denominator. A higher fraction at faster frequencies can reduce the VLF fraction even if absolute VLF power is unchanged. Age and blood pressure affect slow oscillations [39], and AF can alter sympathetic activity [40]. Respiration, carbon dioxide, scalp perfusion and medication could therefore produce similar patterns. The respiratory frequency range alone does not identify a respiratory mechanism. Neither the spectrum nor the damping estimate measures cerebral autoregulation directly. Cardiac damping and RR CV may also covary because variable beat timing shortens the persistence of the optical pulse train, even if vascular properties are unchanged.

Cardiac damping describes the decay of an estimated oscillatory mode. Variable cycle length, waveform changes, filtering and finite windows can all affect that decay. The encoder and modal analysis used the same optical recordings, so their association is not independent validation. An informative control would pass pulse trains with observed RR intervals and fixed pulse shape through the complete pipeline. This would quantify how much of the association timing alone can reproduce. The 0.7 Hz cutoff lies within the cardiac passband, and the sampling-dependent ceiling may omit faster rhythms. The ECG comparison supports the frequency assignment for many windows. It does not validate damping as a measure of vascular function. Windows with poor agreement warrant separate evaluation.

### 4.3. Participant identity and temporal prediction

Stronger identification with pretrained weights could reflect anatomy, optode placement or persistent systemic physiology. Even permuted weights retained identifying information. This makes participant-level separation essential. Short autocorrelation in the main representation motivates testing other time scales. Forecasting used a different input pipeline without high-pass filtering, which limits direct comparison. It does not rule out physiological coupling at other delays or with different targets. Future work could compare waveform encoders [25] with explicit lagged models and evaluate both against held-out recordings using only past samples for scaling and filtering.

### 4.4. Physiological measures, temporal prediction and device effects

LF and Mayer-band damping and frequency showed weak associations with the score (absolute partial ρ ≤ 0.15). Belt-referenced respiratory damping yielded an AUROC of 0.54 (p = 0.74) and correlated weakly with the score (ρ = −0.01, p = 0.95). A fixed-band pole correlated poorly with belt frequency (ρ = 0.08). Modal features alone yielded AUROCs of 0.61–0.68. Combining them with pooled Tiny yielded 0.81. Power in the respiratory range and the decay of a belt-referenced mode describe different properties. The observed power association alone cannot identify a respiratory mechanism.

At an 8-s gap, the difference in prediction gain between aligned and shifted systemic histories was −0.0005 (95% interval −0.007 to 0.007, unadjusted p = 0.90). The device-on minus device-off difference in aligned gain was 0.005 (−0.004 to 0.014, unadjusted p = 0.31). Heart-rate decoding yielded cross-validated R² values of −0.40 with standard processing and −0.53 with additional filtering. A whole-block shift was observed at device activation (p = 0.027). In the time-control analysis, shift magnitude did not differ detectably from within-baseline drift (Wilcoxon p = 0.97). The 100-s segment and non-overlapping thirds analyses yielded p = 0.079 and 0.20, respectively. Change scores discriminated trial arms poorly (AUROC 0.46). The fixed order prevents attribution of this shift to the devices. The mean AF score changed by +0.022 across whole blocks (p = 0.46). Over 100 s, the mean activation change was −0.021 (p = 0.58) and the contrast with baseline drift was −0.099 (p = 0.14). Over 60 s, the activation change was −0.084 (p = 0.075) and baseline drift was +0.169 (p = 0.001), giving a contrast of −0.253 (p = 0.006). The changes shared the last baseline segment. The baseline comparison could not control for changes in recording conditions after activation. This sensitivity to segment length limits attribution to device activation. We found no clear evidence that the change differed by AF history before or after subtracting drift (period by AF history interaction p values from 0.3093 to 0.9245). Cardiac frequency, damping and delay showed no consistent activation effect. The whole-block LF frequency shift and the difference in Mayer damping change by AF history yielded nominal p values of 0.040 and 0.048, respectively. Neither had a within-baseline time control. Only seven participants with AF history received CPN-NMES and three received IPC. Prospective studies with randomised or counterbalanced device order, sham or no-device periods and repeated switching within sessions are needed to estimate device effects on cranial haemodynamics.

### 4.5. Implications for neurological critical care

AF documented before stroke can mark an embolic substrate. Arrhythmia first observed after stroke may also accompany autonomic injury [2,3]. Both pathways can coexist. The association with AF history cannot establish the direction of a heart–brain interaction or diagnose stroke–heart syndrome.

Trained staff can apply an optical cap alongside ECG without transporting a patient to an imaging suite. This could make repeated measurements feasible where access to imaging is limited. The study took place on a stroke unit. Both parent arms had a median interval of two days to monitoring and relatively low median NIHSS scores. Feasibility and signal quality need separate assessment in intensive care and in settings with limited staffing. Sedation, ventilation and vasoactive drugs may change the observed associations.

Trials of rate or rhythm control could test the score as an exploratory physiological endpoint. Its relationship to clinical outcomes remains unknown. The current results cannot guide anticoagulation timing.

### 4.6. Prospective evaluation

A prospective study should distinguish known AF in sinus rhythm, known AF during an episode, newly detected AF and continuously documented sinus rhythm. Blinded ECG adjudication and within-person rhythm transitions would help separate persistent differences from acute effects. Simultaneous beat-to-beat pressure, carbon dioxide, respiration and short-separation optical channels would help identify systemic and scalp contributions. A fixed single-session model should be tested at an independent site against clinical variables, ECG alone and conventional spectra. Incremental prediction of an independently measured perfusion outcome would provide a stronger clinical test than classification of AF history.

In post hoc analyses, changes in AF score correlated with changes in cardiac-band HbO amplitude during baseline (100 s and 60 s, respectively, ρ = 0.52 and 0.54, both p < 0.001). Around activation, the corresponding partial correlations adjusted for AF history were 0.36 (p = 0.018) and 0.43 (p = 0.004). These nominal correlations compare changes across participants. Amplitude changes at activation did not differ detectably from baseline drift at either duration (p = 0.262 and 0.780). Both measures were derived from the same optical recordings, and the analyses at both segment lengths used those recordings. Prospective studies should test whether the association recurs within individuals across repeated ECG-confirmed rhythm transitions after accounting for scalp and systemic haemodynamics.

### 4.7. Limitations

Only ten participants had documented AF. Incomplete ascertainment could bias estimates in either direction. The available variables did not allow adjustment for age, stroke severity, lesion location or medication. Requiring paired blocks may have selected more stable patients. Averaging repeated sessions, some potentially after earlier intervention exposure, differs from scoring a first bedside recording. Whole-recording scaling and zero-phase filtering may also carry information across block boundaries. Training sets overlapped, scores from different folds may differ in scale and the bootstrap omitted refitting. Multiple exploratory comparisons increase the risk of chance findings. Without short-separation regression, the anatomical source of the optical fluctuations remains uncertain [21]. The study did not evaluate ICU outcomes, calibration or external transportability. UBM weights carry a non-commercial licence [22]. The ECG lead configuration was not confirmed, and QRS polarity varied between recordings. With the sign-inverted ECG, the AUROC of the ECGFounder AF probability was 0.67 rather than 0.72, and the partial correlation with UBM scores after adjustment for AF history, RR CV and heart rate was 0.09 rather than 0.14. ECGFounder was not developed to identify AF history outside an episode.

## 5. Conclusion

A pretrained brain model distinguished participants with and without documented AF history using bedside cranial optical recordings after acute ischaemic stroke. Higher scores were associated with greater RR variability and cardiac modal damping. Discrimination persisted during device use in the same participants. Prospective studies should test whether the score tracks adjudicated rhythm transitions within patients and adds information about independently measured cerebral perfusion beyond ECG and conventional optical features.

## Declarations

### Ethics approval and consent to participate

The North East – Newcastle and North Tyneside 1 Research Ethics Committee issued a favourable opinion (25/NE/0090, IRAS 355812). The approved consent and consultee procedures are described in Section 2.1. The parent trial began on 1 July 2025. Registration followed the start of the trial. The record was first submitted to ClinicalTrials.gov on 25 September 2025 (NCT07197996). The AF analysis was exploratory.

### Data availability

Requests for de-identified data should describe the proposed analysis and security arrangements and be addressed to the corresponding author. Access is subject to consent, NHS information governance and sponsor requirements. The supplementary analysis scripts require authorised recordings, aligned epochs and clinical history. The UBM implementation is available at https://github.com/facebookresearch/universal-brain. The supplementary code includes aggregate results for Table S4. ECGFounder code is available at https://github.com/PKUDigitalHealth/ECGFounder and weights at https://huggingface.co/PKUDigitalHealth/ECGFounder.

### CRediT authorship contribution statement

Anirban Dutta: Conceptualization, Methodology, Software, Formal analysis, Writing – original draft. Sandra Leason: Investigation, Resources, Writing – review and editing. Allam Harfoush: Investigation, Resources, Writing – review and editing. Kausik Chatterjee: Investigation, Supervision, Writing – review and editing.

### Declaration of generative AI and AI-assisted technologies in the manuscript preparation process

The authors used Claude (Anthropic) to assist with the development of the analysis code and ChatGPT (OpenAI) to assist with manuscript revision. The authors independently verified the code, analytical methods, results, and manuscript content and take full responsibility for the accuracy and integrity of the published work.

## Acknowledgements

The authors thank the participants and the clinical teams of the RETRAIN Phase 2 trial.

## References

1. Sposato LA, Cipriano LE, Saposnik G, Ruíz Vargas E, Riccio PM, Hachinski V. Diagnosis of atrial fibrillation after stroke and transient ischaemic attack: a systematic review and meta-analysis. Lancet Neurol. 2015;14:377–87. 10.1016/S1474-4422(15)70027-X

2. Kamel H, Okin PM, Elkind MSV, Iadecola C. Atrial fibrillation and mechanisms of stroke: time for a new model. Stroke. 2016;47:895–900. 10.1161/STROKEAHA.115.012004

3. Scheitz JF, Sposato LA, Schulz-Menger J, Nolte CH, Backs J, Endres M. Stroke-Heart Syndrome: Recent Advances and Challenges. J Am Heart Assoc. 2022;11:e026528. 10.1161/JAHA.122.026528

4. Tsang CTW, Choi SE, Bucci T, Lau ACW, Ren Q-W, Huang J-Y, et al. Stroke-heart syndrome and risk of incident dementia among patients with first-ever ischemic stroke: A territory-wide population-based cohort study. Alzheimers Dement. 2025;21:e70716. 10.1002/alz.70716

5. Walkey AJ, Wiener RS, Ghobrial JM, Curtis LH, Benjamin EJ. Incident stroke and mortality associated with new-onset atrial fibrillation in patients hospitalized with severe sepsis. JAMA. 2011;306:2248–54. 10.1001/jama.2011.1615

6. Gardarsdottir M, Sigurdsson S, Aspelund T, Rokita H, Launer LJ, Gudnason V, et al. Atrial fibrillation is associated with decreased total cerebral blood flow and brain perfusion. Europace. 2018;20:1252–8. 10.1093/europace/eux220

7. Lavy S, Stern S, Melamed E, Cooper G, Keren A, Levy P. Effect of chronic atrial fibrillation on regional cerebral blood flow. Stroke. 1980;11:35–8. 10.1161/01.STR.11.1.35

8. Clark DM, Plumb VJ, Epstein AE, Kay GN. Hemodynamic effects of an irregular sequence of ventricular cycle lengths during atrial fibrillation. Journal of the American College of Cardiology. 1997;30:1039–45. 10.1016/S0735-1097(97)00254-4

9. Anselmino M, Scarsoglio S, Saglietto A, Gaita F, Ridolfi L. Transient cerebral hypoperfusion and hypertensive events during atrial fibrillation: a plausible mechanism for cognitive impairment. Sci Rep. 2016;6:28635. 10.1038/srep28635

10. Scarsoglio S, Saglietto A, Anselmino M, Gaita F, Ridolfi L. Alteration of cerebrovascular haemodynamic patterns due to atrial fibrillation: an in silico investigation. Journal of the Royal Society Interface. 2017;14:20170180. 10.1098/rsif.2017.0180

11. Saglietto A, Scarsoglio S, Ridolfi L, Gaita F, Anselmino M. Higher ventricular rate during atrial fibrillation relates to increased cerebral hypoperfusions and hypertensive events. Sci Rep. 2019;9:3779. 10.1038/s41598-019-40445-5

12. Saglietto A, Scarsoglio S, Canova D, Roatta S, Gianotto N, Piccotti A, et al. Increased beat-to-beat variability of cerebral microcirculatory perfusion during atrial fibrillation: a near-infrared spectroscopy study. Europace. 2021;23:1219–26. 10.1093/europace/euab070

13. Junejo RT, Braz ID, Lucas SJE, van Lieshout JJ, Lip GYH, Fisher JP. Impaired cerebrovascular reactivity in patients with atrial fibrillation. Journal of the American College of Cardiology. 2019;73:1230–2. 10.1016/j.jacc.2019.01.009

14. Junejo RT, Braz ID, Lucas SJE, van Lieshout JJ, Phillips AA, Lip GYH, et al. Neurovascular coupling and cerebral autoregulation in atrial fibrillation. J Cereb Blood Flow Metab. 2020;40:1647–57. 10.1177/0271678X19870770

15. Kalantarian S, Stern TA, Mansour M, Ruskin JN. Cognitive impairment associated with atrial fibrillation: a meta-analysis. Annals of Internal Medicine. 2013;158:338–46. 10.7326/0003-4819-158-5-201303050-00007

16. Aries MJH, Elting JW, De Keyser J, Kremer BPH, Vroomen PCAJ. Cerebral autoregulation in stroke: a review of transcranial Doppler studies. Stroke. 2010;41:2697– 704. 10.1161/STROKEAHA.110.594168

17. Beishon L, Vasilopoulos T, Salinet ASM, Levis B, Barnes S, Hills E, et al. Individual patient data meta-analysis of dynamic cerebral autoregulation and functional outcome after ischemic stroke. Stroke. 2024;55:1235–44. 10.1161/STROKEAHA.123.045700

18. Stefanovska A. Coupled oscillators. Complex but not complicated cardiovascular and brain interactions. IEEE Eng Med Biol Mag. 2007;26:25–9. 10.1109/emb.2007.907088

19. Godin PJ, Buchman TG. Uncoupling of biological oscillators: a complementary hypothesis concerning the pathogenesis of multiple organ dysfunction syndrome. Crit Care Med. 1996;24:1107–16. 10.1097/00003246-199607000-00008

20. Scholkmann F, Tachtsidis I, Wolf M, Wolf U. Systemic physiology augmented functional near-infrared spectroscopy: a powerful approach to study the embodied human brain. Neurophotonics. 2022;9:030801. 10.1117/1.NPh.9.3.030801

21. Tachtsidis I, Scholkmann F. False positives and false negatives in functional near-infrared spectroscopy: issues, challenges, and the way forward. Neurophotonics [Internet]. 2016 [cited 2019 Sept 28];3. 10.1117/1.NPh.3.3.031405

22. Banville H, d’Ascoli S, Dahan S, Gadonneix J, Aristimunha B, Benchetrit Y, et al. Universal Brain Model: a unified architecture to scale with human brain activity [Internet]. Meta FAIR; 2026. https://aidemos.atmeta.com/universal-brain/

23. Assran M, Duval Q, Misra I, Bojanowski P, Vincent P, Rabbat M, et al. Self-supervised learning from images with a joint-embedding predictive architecture. 2023. p. 15619–29. 10.1109/CVPR52729.2023.01499

24. Johnson AEW, Pollard TJ, Shen L, Lehman LH, Feng M, Ghassemi M, et al. MIMIC-III, a freely accessible critical care database. Scientific Data. 2016;3:160035. 10.1038/sdata.2016.35

25. Fox B, Hoang D, Jiang J, Jayaraman P, Parekh A, Nadkarni GN, et al. PhysioJEPA: Joint Embedding Representations of Physiological Signals for Real Time Risk Estimation in the Intensive Care Unit. 2026. p. 120–35. https://proceedings.mlr.press/v297/fox26a.html

26. Dutta A, Chatterjee K. Oscillatory Haemodynamic Analysis During Venous-Return Interventions in Hyperacute and Early Acute Ischaemic Stroke: Secondary Analysis Protocol for the RETRAIN Phase 2 Randomized Trial (RR1-DE) [Internet]. Preprints.org; 2026. 10.20944/preprints202611.1341.v1

27. Dutta A, Arora Y, Leason S, Harfoush A, Chatterjee K. Enhancement of cerebral oxygenation by lower-limb neuromuscular electrical stimulation in stroke survivors. Annals of Biomedical Engineering. 2026;54:2643–64. 10.1007/s10439-026-04209-3

28. James GH, Carne TG, Lauffer JP. The natural excitation technique (NExT) for modal parameter extraction from operating structures. International Journal of Analytical and Experimental Modal Analysis. 1995;10:260–77.

29. Schmid PJ. Dynamic mode decomposition of numerical and experimental data. Journal of Fluid Mechanics. Cambridge University Press; 2010;656:5–28. 10.1017/S0022112010001217

30. Dutta A. Output-only modal analysis of prefrontal fNIRS during cognitive task performance: a reproducible frequency shift. NeuroImage: Reports. 2026;6:100438. 10.1016/j.ynirp.2026.100438

31. Williams KJ, Moore HM, Davies AH. Haemodynamic changes with the use of neuromuscular electrical stimulation compared to intermittent pneumatic compression. Phlebology. 2015;30:365–72. 10.1177/0268355514531255

32. Avazzadeh S, O’Farrell A, Flaherty K, O’Connell S, ÓLaighin G, Quinlan L. Comparison of the hemodynamic performance of two neuromuscular electrical stimulation devices applied to the lower limb. Journal of Personalized Medicine. 2020;10:36. 10.3390/jpm10020036

33. Fishburn FA, Ludlum RS, Vaidya CJ, Medvedev AV. Temporal Derivative Distribution Repair (TDDR): A motion correction method for fNIRS. NeuroImage. 2019;184:171–9. 10.1016/j.neuroimage.2018.09.025

34. Gramfort A, Luessi M, Larson E, Engemann DA, Strohmeier D, Brodbeck C, et al. MEG and EEG data analysis with MNE-Python. Front Neurosci. 2013;7:267. 10.3389/fnins.2013.00267

35. Tu JH, Rowley CW, Luchtenburg DM, Brunton SL, Kutz JN. On dynamic mode decomposition: Theory and applications. Journal of Computational Dynamics. American Institute of Mathematical Sciences; 2014;1:391. 10.3934/jcd.2014.1.391

36. Pollonini L, Olds C, Abaya H, Bortfeld H, Beauchamp M, Oghalai J. Auditory cortex activation to natural speech and simulated cochlear implant speech measured with functional near-infrared spectroscopy. Hearing Research. 2014;309:84–93.

37. Julien C. The enigma of Mayer waves: Facts and models. Cardiovasc Res. 2006;70:12–21. 10.1016/j.cardiores.2005.11.008

38. Li J, Aguirre AD, Junior VM, Jin J, Liu C, Zhong L, et al. An Electrocardiogram Foundation Model Built on over 10 Million Recordings. NEJM AI [Internet]. 2025 [cited 2026 Dec 19];2. 10.1056/AIoa2401033

39. Vermeij A, Meel-van den Abeelen ASS, Kessels RPC, van Beek AHEA, Claassen JAHR. Very-low-frequency oscillations of cerebral hemodynamics and blood pressure are affected by aging and cognitive load. Neuroimage. 2014;85 Pt 1:608–15. 10.1016/j.neuroimage.2013.04.107

40. Wasmund SL, Li JM, Page RL, Joglar JA, Kowal RC, Smith ML, et al. Effect of atrial fibrillation and an irregular ventricular response on sympathetic nerve activity in human subjects. Circulation. 2003;107:2011–5. 10.1161/01.CIR.0000064900.76674.CC

